# Biopsy-derived patient avatars identify tumors unlikely to respond to neoadjuvant chemoradiotherapy in rectal cancer

**DOI:** 10.64898/2026.12.22.26369853

**Authors:** Bruna Costa, Oriol Parés, Charlotte Ceuppens, Shermann Brandão, Ricardo Rio-Tinto, Laura M. Fernandez, Raquel Cavaco, António Gomes, Mireia Castillo-Martin, Tânia Carvalho, Maria J. Barata, Beatriz Carvalho, Brechtje Grotenhuis, Geerard Beets, Rita Fior

## Abstract

**Background & Aims:** Neoadjuvant therapy has expanded opportunities for organ preservation in rectal cancer. However, patients with resistant tumors may undergo months of ineffective treatment, experience unnecessary toxicity, and face delays in definitive surgery. Despite advances in imaging and molecular profiling, pretreatment identification of these patients remains a major unmet clinical need. We investigated whether rapid functional testing of pretreatment endoscopic biopsies could identify resistance to neoadjuvant therapy.

**Methods:** In a prospective, 2-center study, pretreatment endoscopic biopsies from patients with rectal cancer were used to generate zebrafish patient-derived xenografts (zAvatars). zAvatars were exposed to radiation-based treatment regimens mirroring those administered to the corresponding patients. Within approximately 10 days of biopsy collection, treatment-induced tumor cell apoptosis was assessed and compared with individual treatment outcomes determined through integrated clinical, radiologic, and pathologic assessments.

**Results:** Of 55 patients enrolled, zAvatars were successfully established from 39 (71%). Optimization of endoscopic sampling using cold-snare macrobiopsies significantly increased the establishment rate from 40% to 77.5% (P = .0213). Matched functional and clinical response data were available for 30 patients. Treatment-induced apoptosis was significantly higher in zAvatars derived from responders than from poor responders (P = .0188). The zAvatar assay predicted clinical response with 100% sensitivity, 64.3% specificity, 76.2% positive predictive value and 100% negative predictive value with an overall 83.3% accuracy. Importantly, all patients whose tumors were classified as resistant had a poor clinical response (negative predictive value of 100%). Functional profiling further revealed differential contributions of radiation and chemotherapy to treatment response and changes in therapeutic sensitivity following neoadjuvant therapy and at recurrence.

**Conclusions:** Biopsy-derived zAvatars provide a rapid functional assessment of tumor sensitivity in rectal cancer before treatment initiation, within a timeframe compatible with neoadjuvant treatment planning. Following independent validation, this approach could change clinical practice by guiding treatment selection, sparing patients unlikely to respond from ineffective therapy and unnecessary toxicity, and supporting the selection of candidates for upfront surgery.

**HIGHLIGHTS:**

- zAvatars enable functional assessment of rectal cancer endoscopic biopsies for neoadjuvant treatment response within 10 days.
- Tumors classified as zAvatar-resistant corresponded to clinical poor responders to radiotherapy-based regimens.
- zAvatars reveal differential contributions of radiotherapy and chemotherapy to treatment response.
- Longitudinal profiling captures evolution in treatment sensitivity following therapy and at recurrence.

## INTRODUCTION

Neoadjuvant treatment is a cornerstone of management for many patients with rectal cancer (RC), particularly those with locally advanced disease, but substantial heterogeneity in treatment response remains a major clinical challenge. Treatment strategies have evolved substantially over the past decade, with emphasis on individualizing the sequence and intensity of neoadjuvant therapy. Conventional long-course chemoradiotherapy (LC-RT) and short-course radiotherapy (SCRT) remain established approaches, while total neoadjuvant therapy (TNT) has introduced strategies incorporating systemic chemotherapy into the preoperative treatment course^1–4^. Moreover, with increasing interest in organ preservation in RC patients, neoadjuvant radiotherapy (RT) is also being considered in early-stage disease, aiming to achieve a clinical complete response and avoid radical surgery ^5,6^.

However, substantial interpatient variability in response to neoadjuvant treatment remains, with important clinical implications for both upfront and subsequent treatment decisions. Patients achieving a complete or near-complete clinical response after neoadjuvant treatment may be considered candidates for organ-preserving strategies, including a structured Watch-and-Wait approach, potentially avoiding radical surgery with its associated morbidity and long-term impact on quality of life. Conversely, patients with a poor response may require timely escalation to surgery or consideration of alternative therapeutic strategies ^2,7–10^. This heterogeneity highlights the need for reliable tools to predict treatment response and support individualized therapeutic decision-making in RC patients.

Currently, treatment decisions are largely guided by clinicopathological and imaging features, which have limited ability to predict an individual patient’s response to radiotherapy ^9^. Patient-derived models, particularly organoid-based approaches, have shown promising predictive value for treatment response in RC ^11–14^, but their translation into clinical practice remains challenging. Prolonged tumor expansion, complex workflows, and lengthy experimental timelines preclude timely implementation within the relatively short interval between diagnosis and initiation of neoadjuvant treatment in routine clinical practice.

A clinically useful functional assay should capture relevant features of an individual tumor’s response while generating results within a timeframe compatible with treatment planning. The zebrafish patient-derived tumor avatar (zAvatar) platform offers a potential solution. By generating tumor Avatars directly from patient-derived tumor samples, the zAvatar-test enables functional assessment of treatment response without the need of *in vitro* tumor expansion ^15–19^. Importantly, results can be obtained within a relatively short timeframe (approximately 10 days), compatible in daily clinical practice for informing treatment decisions. We previously established a radiotherapy protocol specifically adapted to the zebrafish larvae model and showed that it can distinguish radiosensitive from radioresistant tumors^20^ . In addition, we have performed co-clinical studies using the zAvatar-test, demonstrating high predictive values across several tumor types ^21–24^. Together, these findings provide a rationale for evaluating the zAvatar-test as a functional approach to assess radiotherapy sensitivity and clinical response in RC patients.

In this study, we prospectively evaluated the feasibility and predictive performance of the zAvatar-test generated from RC pretreatment endoscopic tumor biopsies from patients scheduled for neoadjuvant RT-based treatment. We investigated whether functional response measured in zAvatars could predict clinical response, aiming to establish a rapid and clinically compatible approach to individualized treatment assessment in RC

## METHODS

### Patient clinical data and study design

The study was approved by the Ethics Committee of the Champalimaud Foundation (CF) and the Netherlands Cancer Institute (NKI). Written informed consent was obtained from all patients. Eligible patients were aged ≥18 years and diagnosed with RC before initiation of neoadjuvant radiotherapy-based treatment. Pretreatment endoscopic biopsy were collected for diagnostic purposes and zAvatar generation (**Figure 1**).

**Figure 1.**
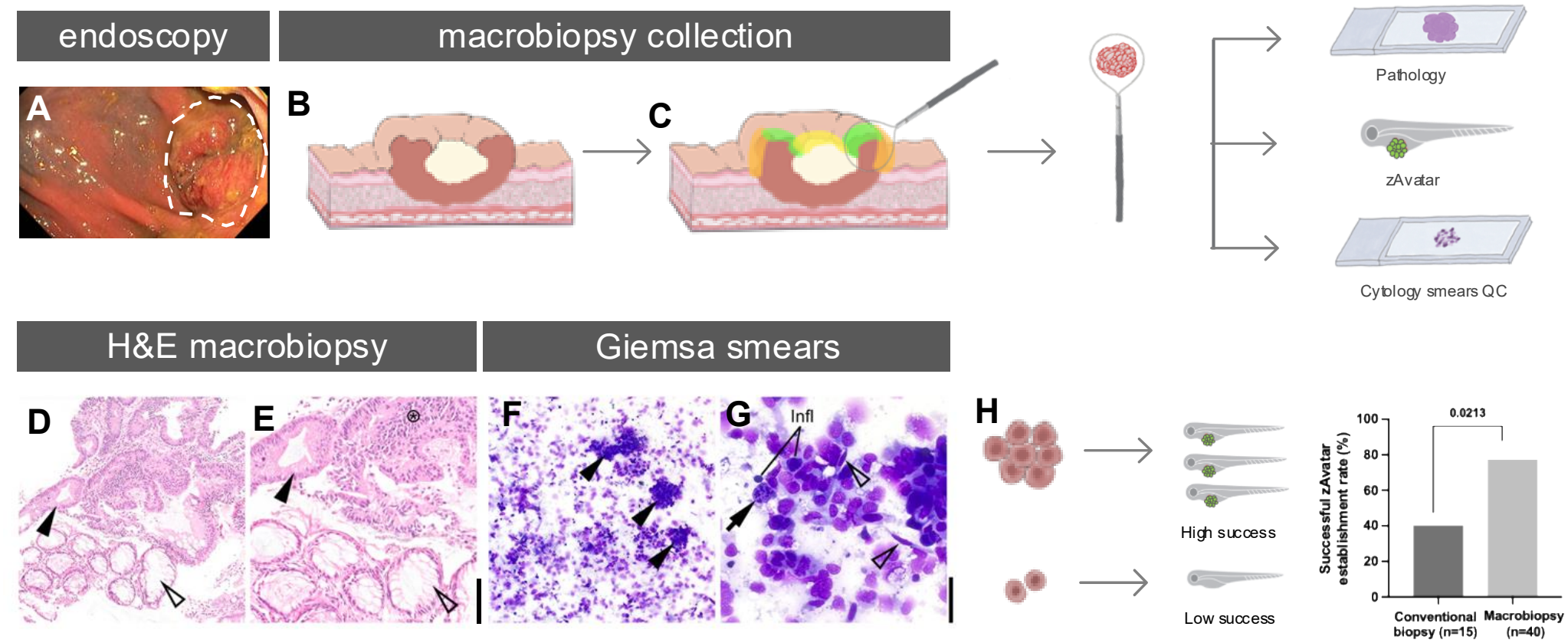
Optimised rectal cancer macrobiopsy collection improves zAvatar feasibility. (A) Representative white-light endoscopy of a rectal adenocarcinoma patient included in the study. Dashed lines delineate the tumor area. (B, C) Schematic illustration of macrobiopsy collection using a cold snare, targeting viable tumor tissue (green). Collected tissue was divided for routine histopathological examination, zAvatar generation, and cytological quality assessment. Smears were prepared before injection and assessed while the experiments were ongoing. (D, E) Representative low- and high-magnification H&E-stained sections of a macrobiopsy from patient 139CF, showing glandular profiles with a more cellular appearance (solid arrowhead) and profiles with abundant pale, mucin-containing cytoplasm (open arrowhead), within associated stroma (asterisk). (F, G) Corresponding Giemsa-stained cytological smears showing cohesive clusters of pleomorphic epithelial cells (solid arrowheads in F) and scattered individual cells. At higher magnification (G), cellular and nuclear pleomorphism and mitotic figures (solid arrows) are visible. Admixed lymphocytes (Ly) and spindle-shaped stromal cells (open arrowheads) occur within a background of cellular debris. (H) Association between tumor cellularity and successful zAvatar establishment. Macrobiopsy samples yielded a significantly higher zAvatar establishment rate than conventional biopsies (Fisher exact test, *P=0.0213). H&E (D, scale bar = 200 µm; E, scale bar = 100 µm) and Giemsa (F, scale bar = 150 µm; G, scale bar = 40 µm*).

Patients were treated according to standard-of-care ESMO guidelines ^4,25^, following multidisciplinary team (MDT) decisions at each institution. Demographic, clinicopathological, molecular, treatment, and surgical/pathological outcome data were collected. Baseline patient and tumor characteristics are summarized in **Supplementary Table S1**, with individual patient-level clinical data and response assessments provided in **Supplementary Table S2**. Follow-up followed institutional protocols, including clinical assessment, pelvic magnetic resonance imaging (MRI) and rectosigmoidoscopy (RS) at approximately 3 and 6 months after completion of neoadjuvant radiotherapy. zAvatar results were evaluated prospectively and blinded to clinical response. Researchers were aware only of the administered radiotherapy-based regimen. Following assay completion, results were shared with treating physicians for correlation with clinical outcomes (**Supplementary Table S3**).

### Assessment of patient response

Clinical response was assessed by integrating MRI, endoscopic and clinical findings. MRI evaluation included the five-point MRI tumor regression grade (mrTRG) scale ^26^ and a three-point diffusion-weighted imaging (DWI) ^27^. Radiological poor response was defined as mrTRG4–5 with persistent restricted diffusion (DWI score 3). For patients undergoing surgery, pathological response was evaluated using the five-tier Mandard tumor regression grade (TRG) system ^28^.

For comparison with the zAvatar-test, patients were dichotomized as responders (including partial, near-complete, and complete responses) or non-responders (poor or absent response). When both MRI and pathological assessments were available, pathological assessment was prioritized for final classification. Consequently, the poor-response group was not restricted to patients presenting with mrTRG4–5. Detailed response assessment criteria are provided in **Supplementary Methods S1**.

### Zebrafish care and handling

*In vivo* experiments were performed using zebrafish (*Danio rerio*), which were maintained and handled in accordance with European Animal Welfare Legislation, Directive (2010/63/EU) and the guidelines of the Champalimaud Fish Platform. All procedures were approved by the institutional and national regulatory bodies, including ORBEA and DGAV. The *nacre, casper* and Tg(*fli1:eGFP*)^29^ lines were used.

### Biopsy processing and microinjection

Cryopreserved patient samples were thawed, processed and labelled with CellTracker™ Deep Red as previously described ^21,30^. Cell viability was assessed by trypan blue exclusion, and Giemsa staining was performed to evaluate sample quality and cellular composition. Tumor cells were microinjected into the perivitelline space (PVS) of 2 days post-fertilization (2dpf) zebrafish larvae using a pneumatic microinjector. Xenografts were maintained at 34°C in an incubator until analysis ^31^. Details are provided in **Supplementary Methods S2 and S3.**

### zAvatar treatment and analysis

At 1-day post-injection (dpi), successfully injected larvae were randomly assigned to control (E3 medium) or treatment groups, which always received irradiation (25 Gy), either alone or in combination with 5-fluorouracil (5FU), CAPOX, or CAPIRI, depending on treatment regimens.

For irradiation experiments, Avatars were exposed to a single 25 Gy dose, according to a previously established protocol developed by our group ^20^. Treatment solutions were renewed at 2 dpi, and xenografts were fixed at 3 dpi. Whole-mount immunofluorescence was performed as previously described ^30,31^. The following primary antibodies were used: rabbit anti-cleaved Caspase-3 and mouse anti-human mitochondria.

Xenografts were imaged by confocal microscopy and tumor size and apoptosis were manually analysed using ImageJ software. Tumor size was quantified by counting DAPI-positive/Deep Red-positive tumor cells, while apoptosis was quantified as the percentage of activated caspase-3-positive tumor cells. Both parameters were expressed as fold change relative to untreated controls. Detailed experimental procedures are provided in **Supplementary Methods S2.**

### Statistical analysis

Categorical variables are presented as frequencies and percentages, and continuous variables are summarized as median, first quartile (Q1), third quartile (Q3), interquartile range (IQR), minimum, and maximum. Analyses were performed using available data for each variable, without imputation of missing values. Receiver operating characteristic (ROC) curve analysis was performed to evaluate the ability of zAvatar-induced apoptosis to discriminate between responders and non-responders. The area under the curve (AUC) and corresponding 95% confidence interval (CI) were calculated. The optimal apoptosis cut-off was determined using the Youden index. Sensitivity, specificity, positive predictive value (PPV), negative predictive value (NPV), and overall accuracy were subsequently calculated, considering clinical response as the positive outcome.

Experimental comparisons between two groups were performed using an unpaired Student’s t-test or the Mann–Whitney U test, as appropriate. For comparisons involving more than two independent groups, the Kruskal–Wallis test followed by Dunn’s multiple comparisons test was used. Adjusted p-values are reported for multiple comparisons. All tests were two-sided, and *p* values < 0.05 were considered statistically significant. Data are presented as mean ± standard error of the mean (SEM), unless otherwise indicated. Details are provided in **Supplementary Methods S4**.

Clinical and experimental data were integrated using pandas (v2.2.3) and NumPy (v2.4.6) in Python (v3.13.18). Individual patient-level data were visualised as a waterfall plot with an accompanying clinicopathological annotation heatmap using Matplotlib (v3.10.0).

## RESULTS

### Study design and patient characteristics

Fifty-five patients diagnosed with RC were recruited from two institutions: 35 from the Champalimaud Foundation (CF), Lisbon, and 20 from the Netherlands Cancer Institute (NKI), Amsterdam. Treatment-naïve rectal tumor biopsies were collected and cryopreserved. zAvatars were successfully generated from 39 biopsy samples (success rate of 71%). The main limitation to successful zAvatar establishment was insufficient viable tumor material in the biopsy samples, either due to limited tissue obtained or low tumor cellularity. A quality control (QC) smear was performed before injection, and samples with an overall QC score below 50 were considered unsuitable for injection (**Supplementary Table S4**).

Zebrafish Avatars were exposed to the (chemo)radiotherapy regimen corresponding to that received by the patient. Three experiments could not be completed due to zAvatar mortality, and six were excluded from the clinical correlation analysis because of discrepancies between experimental and clinical treatment regimens (**Supplementary Figure S1**). The final cohort therefore comprised 30 patients with matched zAvatar and clinical treatment responses. The median age of patients was 64 years (range 44–92); 23 (77%) were men and seven (23%) were women. Most patients had cT3–4 tumors (24 [80%]), 20 (67%) had clinically positive lymph nodes, and seven (23%) had metastatic disease at diagnosis. Seventeen (57%) patients received long-course radiotherapy and 13 (43%) received short-course radiotherapy. Detailed baseline demographic and clinicopathological characteristics are provided in **Supplementary Table S1.**

### Optimised endoscopic macrobiopsy improves rectal cancer zAvatar establishment

We found that successful generation of zAvatars is critically dependent on the quality and quantity of tumor tissue obtained during endoscopic sampling. During the initial phase of the study, conventional forceps biopsies frequently yielded insufficient material for xenografting, often containing limited tumor tissue, necrotic debris or adenomatous tissue with dysplasia, reducing the proportion of viable carcinoma cells available for engraftment and increasing the likelihood of unsuccessful zAvatar generation.

To overcome these limitations, we adopted a cold-snare macrobiopsy technique using a 10-mm snare to collect larger tissue fragments from the viable tumor region (**Figure 1**). ^32,33^. Biopsy location was also critical, as peripheral regions were more likely to contain adenomatous tissue, whereas central regions frequently showed necrosis. Targeting the intermediate tumor region maximized the recovery of viable carcinoma tissue (**Figure 1A–C**). This protocol was developed by a gastroenterologist at the CF and subsequently shared and implemented by the NKI team, improving the success of the assay.

Histological assessment of macrobiopsy material confirmed well-preserved tumor architecture, including irregular glands and villous/papillary structures, with minimal artefacts and preserved nuclear detail (**Figure 1D, E**). Cytological smears further confirmed sample quality prior to injection, revealing cohesive clusters of pleomorphic carcinoma cells alongside stromal elements (**Figure 1F, G**).

Importantly, optimized endoscopic sampling significantly increased the zAvatar establishment rate from 40% with conventional forceps biopsies to 77.5% with cold-snare macrobiopsies (P = .0213; **Figure 1H**), supporting the feasibility of integrating the zAvatar assay into the diagnostic pathway of patients with rectal cancer.

### Rectal cancer zAvatars identify patients with poor response to neoadjuvant radiotherapy-based treatment

We previously established a radiotherapy (RT) protocol in which xenografts are irradiated with a single 25 Gy dose using the same linear accelerator used for patient treatment at the CF. This protocol effectively distinguishes radiosensitive from radioresistant tumors, including in polyclonal tumor models ^20^. Here, zAvatars generated from pretreatment endoscopic biopsies were exposed to RT at 1-day post-injection (dpi), with or without chemotherapy according to the corresponding patient’s treatment regimen, and compared to untreated controls (**Figure 2A**). All zAvatar treatment responses were assessed prospectively, before clinical response evaluations and pathological outcomes were available.

**Figure 2.**
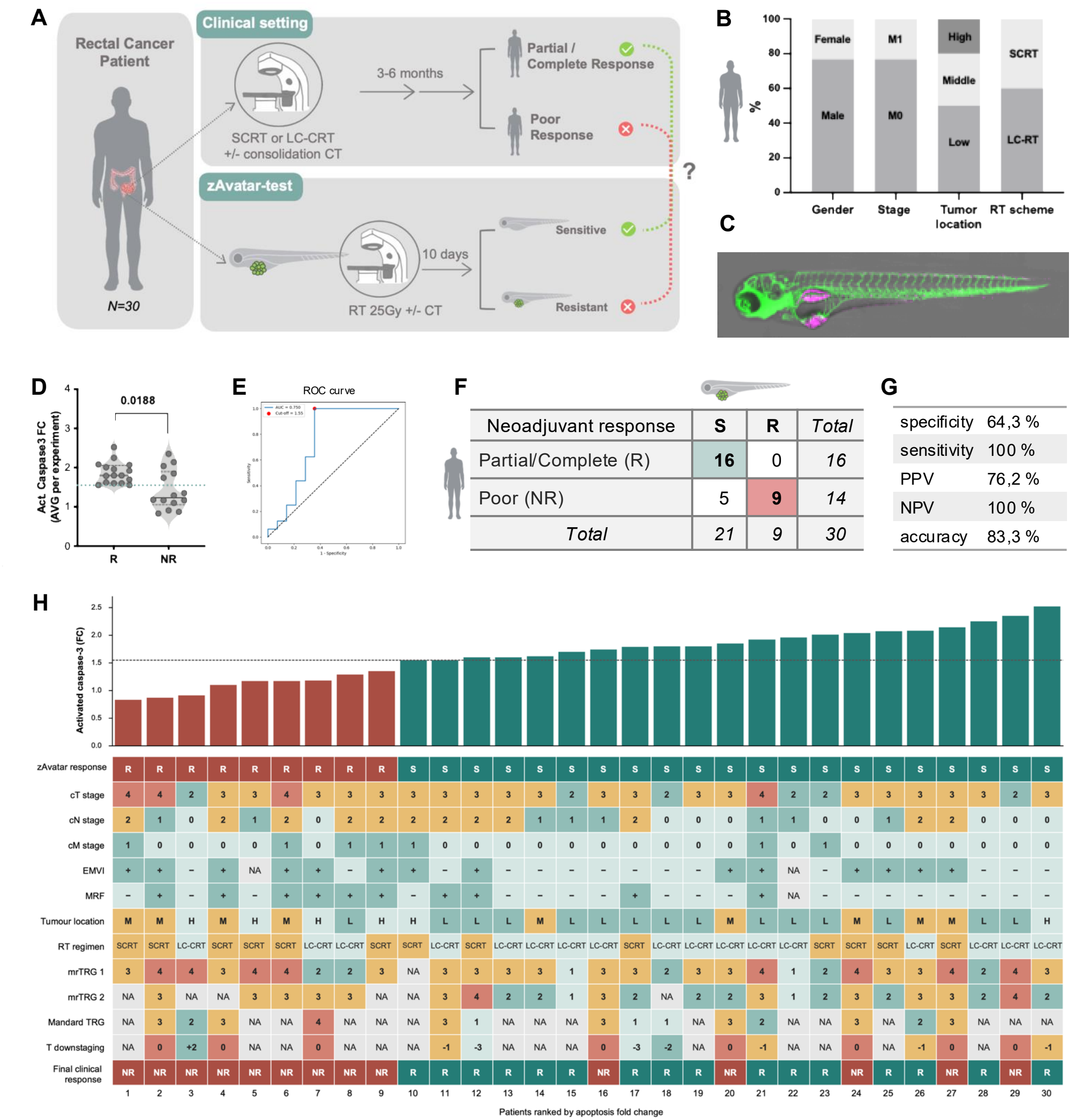
Rectal cancer zAvatars identify patients with poor response to neoadjuvant chemoradiation. (A) Schematic overview of the study design. Biopsy specimens from RC patients were used to generate zAvatars, which were treated with radiotherapy (RT; 25 Gy), with or without chemotherapy, mirroring the treatment received by the corresponding patients, who underwent either short-course radiotherapy (SCRT) or long-course neoadjuvant chemoradiotherapy (LCRT), with or without consolidation chemotherapy in both regimens. (B) Summary of patient characteristics, including sex, metastatic stage at diagnosis, tumor location within the rectum (distance from the anal verge), and RT regimen (N=30). (C) Representative whole-mount image of a zAvatar at 1 day post-injection (dpi). Endothelial vessels (Tg(fli1:eGFP)) are shown in green and tumor cells (CellTracker Deep Red) in magenta. (D) Average apoptosis fold change (FC) relative to untreated controls in responder (R) and non-responder (NR) patients. Each dot represents one patient (average value across all analyzed zAvatars). zAvatars derived from responder patients (N=16; 316 zAvatars analyzed) exhibited significantly higher apoptosis than those derived from non-responder patients (N=14; 243 zAvatars analyzed) (P=0.0188). (E) ROC analysis using the average apoptosis fold change shown in (D). The area under the curve (AUC) was 0.750, and a cutoff value of 1.55 was identified as the optimal threshold to distinguish responders from non-responders. (F) Confusion matrix comparing clinical response with zAvatar prediction. Patients with apoptosis fold change >1.55 were classified as predicted responders, whereas those with a fold change ≤1.55 were classified as predicted non-responders. (G) Performance metrics of the zAvatar assay, including sensitivity, specificity, positive predictive value (PPV), negative predictive value (NPV), and overall accuracy. (H) Individual patient-level representation of zAvatar treatment response, baseline clinicopathological characteristics, neoadjuvant treatment regimens, and clinical outcomes. Patients are ranked in ascending order of apoptosis fold change, with the dashed horizontal line indicating the threshold identified. The heatmap integrates zAvatar response classification (sensitive or resistant), clinical TNM stage, extramural venous invasion (EMVI), mesorectal fascia (MRF) involvement, tumor location (L-low; M-middle; H-high), RT treatment regimen, MRI-based tumor regression grade (mrTRG) at the first and second response assessments, pathological tumor regression grade (Mandard TRG), tumor T-stage downstaging, and final clinical response based on integrated clinical, radiological, and pathological assessments. R-responder; NR=non-responder; NA=not available or not reported.

Clinical response was assessed at 3 and 6 months after completion of neoadjuvant therapy by multidisciplinary evaluation using magnetic resonance imaging (MRI), endoscopy and clinical examination. For patients undergoing surgical resection, pathological assessment was considered the reference standard for treatment response. Summary of patient characteristics and a representative confocal image of a RC zAvatar are shown in **Figures 2B and 2C**. After 48h of treatment, zAvatars apoptosis, tumor size and micrometastatic dissemination were assessed by single-cell confocal microscopy^30,31^.

Treatment response was evaluated by quantifying treatment-induced apoptosis (activated caspase-3-fold change relative to untreated controls), the primary functional readout of therapeutic efficacy in this model, as we have previously demonstrated ^21,22,24^. RT-based treatment induced significantly higher levels of apoptosis in zAvatars derived from clinically responding patients than in those from poor responders (*P= 0.0188*; **Figure 2D**). Receiver operating characteristic (ROC) analysis identified an optimal activated caspase-3 fold-change cut-off of 1.55 (AUC = 0.75), which was subsequently used to classify zAvatar responses (**Figure 2E**). In contrast, treatment-induced changes in tumor size and metastatic dissemination did not differ significantly between clinically responding and poor responding patients (**Supplementary Figure S3**).

Using the established threshold, the zAvatar-test classified 21 tumors as treatment-sensitive and 9 as treatment-resistant. Of the 21 tumors classified as sensitive, 16 corresponded to clinical responders. Conversely, all nine tumors classified as resistant corresponded to patients with poor clinical response.

Considering clinical response as the positive outcome, the zAvatar-test achieved a sensitivity of 100%, specificity of 64.3%, positive predictive value of 76.2%, negative predictive value of 100%, and overall accuracy of 83.3% (**Figure 2F-G**).

The distribution of individual zAvatar apoptotic responses, together with baseline clinical characteristics, neoadjuvant treatment regimens and corresponding clinical responses, is presented in **Figure 2H**. Of the 30 patients analysed, 16 (53%) were classified as responders (partial, near-complete or complete response) and 14 (47%) as poor responders.

These findings demonstrate that treatment-induced apoptosis measured in RC zAvatars identifies tumors unlikely to respond to neoadjuvant RT-based regimens, supporting its potential utility as a functional biomarker of intrinsic radioresistance.

### zAvatars detect heterogeneous responses to radiation and chemotherapy combinations

To investigate the individual contribution of radiotherapy (RT) and chemotherapy (CT) to therapeutic response, whenever sufficient tumor material was available, RC zAvatars were exposed to RT alone or to the chemoradiotherapy regimen administered clinically, including concomitant and/or consolidation CT. This experimental design enabled functional dissection of the relative contribution of each treatment modality, which cannot be readily evaluated in patients receiving combined therapy (**Figure 3**).

**Figure 3.**
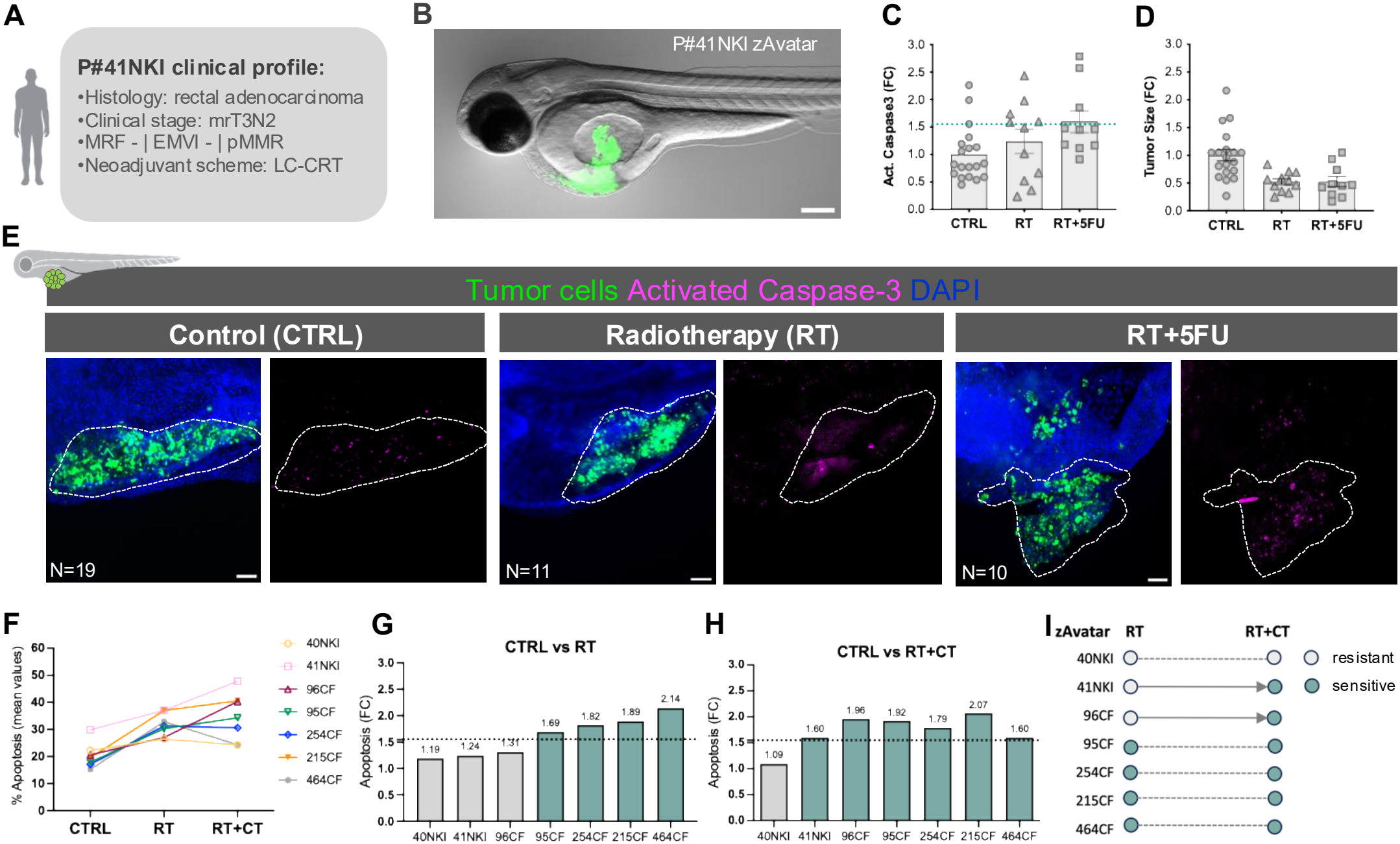
zAvatars detect heterogeneous responses to radiation and chemotherapy combinations. (A) Clinical characteristics of patient P#41NKI, shown as a representative example of the analyses performed across the patient cohort. MRF: mesorectal fascia; EMVI: extramural venous invasion; pMMR: proficient mismatch repair. (B) Representative zAvatar from patient P#41NKI at 1-day post-injection (dpi), acquired using a Zeiss stereomicroscope. Tumor cells are labeled with CellTracker Deep Red (green). Scale bar=200 μm. (C) Quantification of activated caspase-3-fold change (*P=*0.8995*; P=*0.0495) and (D) tumor size fold change (*P=*0.0051*; P=*0.0052) at 3 dpi. Data in C and D are expressed as AVG ± SEM. Each symbol represents one zAvatar and the total number (*N*) of zAvatars analysed is indicated in the images. (E) Representative images of zAvatars at 3 dpi following control (CTRL), radiotherapy (RT, 25 Gy), or concurrent RT plus 5-fluorouracil (RT+5FU) treatment. Tumor cells are labelled with CellTracker Deep Red (green), activated caspase-3 is shown in magenta, and nuclei are stained with DAPI (blue). Images show maximum intensity Z-projections. Dashed white lines delineate the tumor area. Scale bar=50 μm. (F) Percentage apoptosis values for seven patient-derived zAvatars tested with RT alone or RT combined with chemotherapy (RT+CT). (G–H) Bar plots showing apoptosis fold change relative to untreated controls following RT alone or RT+CT. Patients are ordered according to the RT response shown in (G) and maintained in the same order in (H). The dashed lines in graphs C, G and H indicate the apoptosis threshold (1.55). (I) Schematic summary of the response patterns observed across patient-derived zAvatars.

As a representative example, zAvatars from patient 41NKI (**Figure 3A,B**) showed no significant increase in treatment-induced apoptosis following RT alone, whereas the addition of 5-fluorouracil (5-FU) significantly enhanced apoptosis and reduced tumor size, indicating a radiosensitizing effect of chemotherapy (**Figure 3C-E**). This was accompanied by a decrease in the implantation rate and metastatic potential (**Supplementary Figure S4**).

Comparison of treatment-induced apoptosis following RT alone and combined treatment across additional zAvatars revealed marked interpatient heterogeneity (**Figure 3F-H**). Some tumors exhibited comparable apoptotic responses to RT alone and combined treatment, indicating intrinsic radiosensitivity with limited additional benefit from chemotherapy. In contrast, other tumors demonstrated substantially greater apoptosis after the addition of chemotherapy, consistent with chemotherapy-mediated radiosensitization. Conversely, one tumor displayed minimal apoptotic induction under both treatment conditions, suggesting persistent treatment resistance (**Figure 3I**).

Collectively, these findings demonstrate that RC zAvatars enable functional separation of the effects of radiotherapy and chemotherapy, revealing distinct response profiles that cannot be individually assessed following combined clinical treatment.

### zAvatars anticipated pathological response when clinical imaging was misleading

Several illustrative cases emerged from our co-clinical study, demonstrating the added value of zAvatars in treatment response assessment. Here, we highlight two representative patients in whom conventional imaging evaluation did not accurately predict the pathological response to neoadjuvant therapy (**Figure 4**).

**Figure 4.**
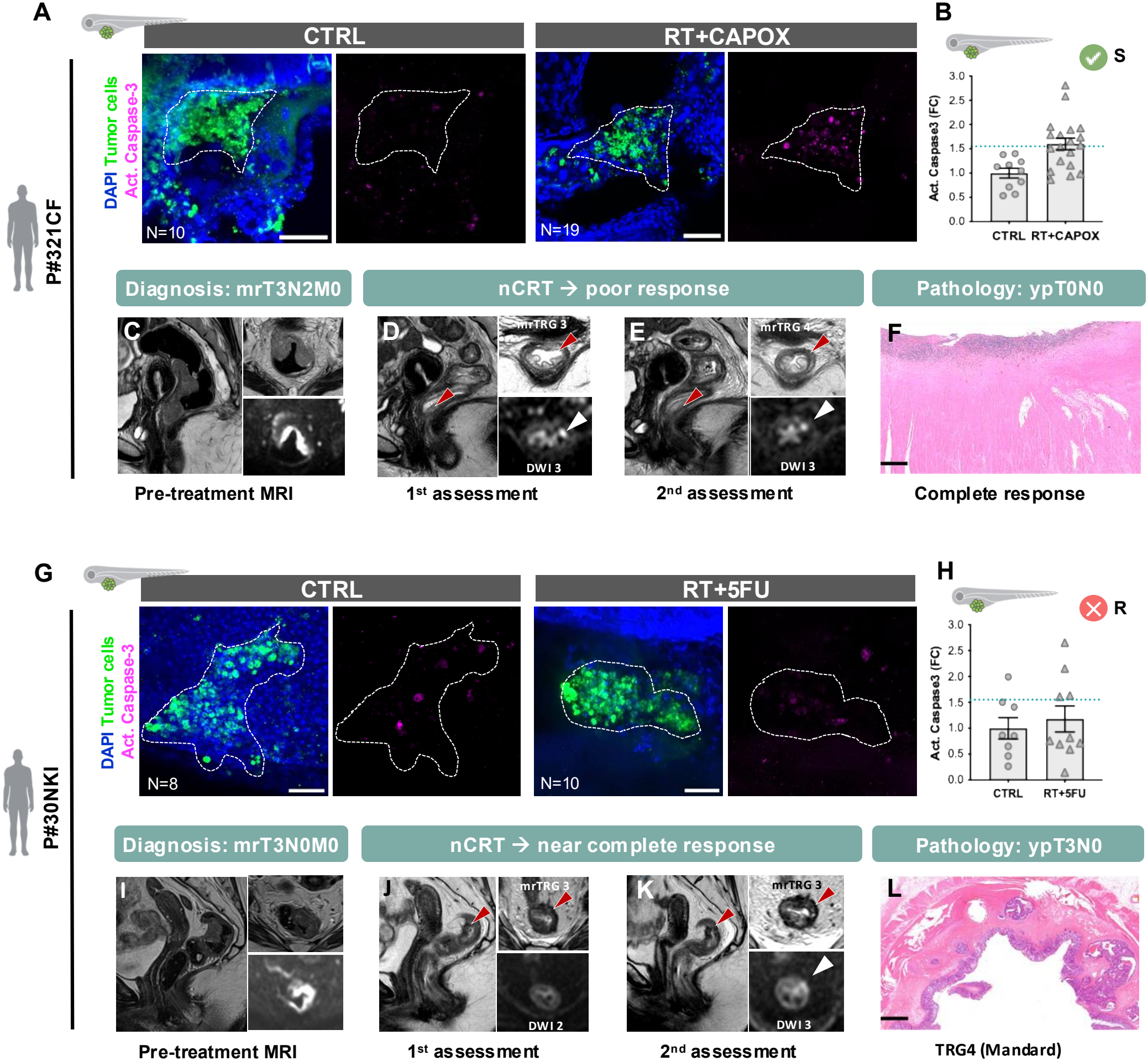
zAvatars anticipated pathological response when clinical imaging was misleading. (A) Representative zAvatar images generated from patient P#321CF following control (CTRL) or RT+CAPOX treatment. Tumor cells are labeled with anti-human mitochondria antibody (green), activated caspase-3 is shown in magenta, and nuclei are stained with DAPI (blue). Images show maximum intensity Z-projections. (B) Quantification of apoptosis fold change (*P=*0.0019). (C–F) Baseline MRI before neoadjuvant chemoradiotherapy (C), and MRI assessments at 3 (D) and 6 months (E), suggested a poor clinical response. Red arrowheads indicate the residual intermediate “tumor” signal intensity while the white arrowheads indicate the minimal focus of restricted diffusion. (F) Histopathological assessment of the resected specimen following TME demonstrated a complete pathological response (ypT0N0), consistent with the zAvatar prediction. (G) Representative zAvatar images generated from patient P#30NKI following CTRL or RT+5FU treatment. The same color code and imaging representation as in (A) were used. (H) Quantification of apoptosis fold change (*P=*0.7618). (I–L) Baseline MRI before treatment (I), and MRI assessments at 3 (J) and 6 months (K). The first restaging suggested a near-complete clinical response, whereas at 6 months a small focus of restricted diffusion appeared in the tumor bed. Red arrowheads indicate the minimal residual intermediate “tumor” signal intensity while the white arrowhead indicates the small area of restricted diffusion (only clearly seen at 2^nd^ assessment). (L) Histopathological assessment of the resected specimen following TME revealed residual disease (ypT3N0; Mandard TRG4), consistent with the zAvatar prediction of treatment resistance. Dashed white lines delineate the tumor area. Data in B and H is expressed as AVG ± SEM. Each symbol represents one zAvatar and the total number (*N*) of zAvatars analyzed is indicated in the images. Scale bars: zAvatar images = 50 μm; H&E=1 mm.

Patient 321CF, diagnosed with locally advanced rectal cancer (mrT3N2M0), received SCRT followed by consolidation CAPOX. zAvatars generated from the diagnostic biopsy showed a favorable response to the treatment regimen, as evidenced by increased apoptosis (**Figure 4A, B**) and reduced tumor size (**Supplementary Figure S5A**).

However, serial MRI assessments suggested an incomplete response (mrTRG3). At the second evaluation (6 months), a slight increase in tumor dimensions (+10%) was accompanied by worsening MRI response characteristics (mrTRG4), indicative of predominant intermediate signal over fibrosis/acellular mucin (**Figure 4 C-F**). The patient was therefore classified as a poor clinical responder and referred for total mesorectal excision (TME). At the time, the zAvatar prediction appeared discordant with the clinical assessment. Unexpectedly, pathological examination revealed a complete response (ypT0N0), (**Figure 4F**), indicated that the conventional clinical and MRI assessments had underestimated the treatment response. Notably, the zebrafish Avatar prediction was consistent with the final pathological outcome, correctly identifying the tumor as treatment-sensitive despite the misleading conventional assessment.

Conversely, patient 30NKI (mrT3N0M0), underwent LC-RT. The corresponding zAvatars showed no differences in treatment-induced apoptosis or tumor size following chemoradiotherapy, identifying the tumor as treatment-resistant (**Figure 4G-H and Supplementary Figure S5B**). Initial assessment at 3 months suggested a very good response, without significant diffusion restriction but with small areas of intermediate signal on T2. At second evaluation at 6 months, endoscopy showed normalized mucosa, suggestive of complete response, whereas MRI revealed increasing diffusion restriction that could not exclude possible minimal residual tumor (**Figure 4 I-K**). Again, we thought the zAvatar test was not matching. However, surgery subsequently confirmed substantial residual adenocarcinoma (ypT3N0; Mandard TRG4; **Figure 4L**), consistent with the resistant phenotype identified by the zAvatars.

In both cases, zebrafish Avatars captured tumor sensitivity that was not fully reflected by standard clinical and imaging assessment, underscoring their potential to complement current response evaluation strategies and support clinical decision-making.

### Longitudinal functional profiling reveals dynamic evolution in rectal cancer therapeutic sensitivity

To investigate whether zAvatars could capture changes in therapeutic sensitivity over time, we analysed two cases from our cohort in which paired longitudinal tumor specimens were available at distinct clinical timepoints (**Figure 5**).

**Figure 5.**
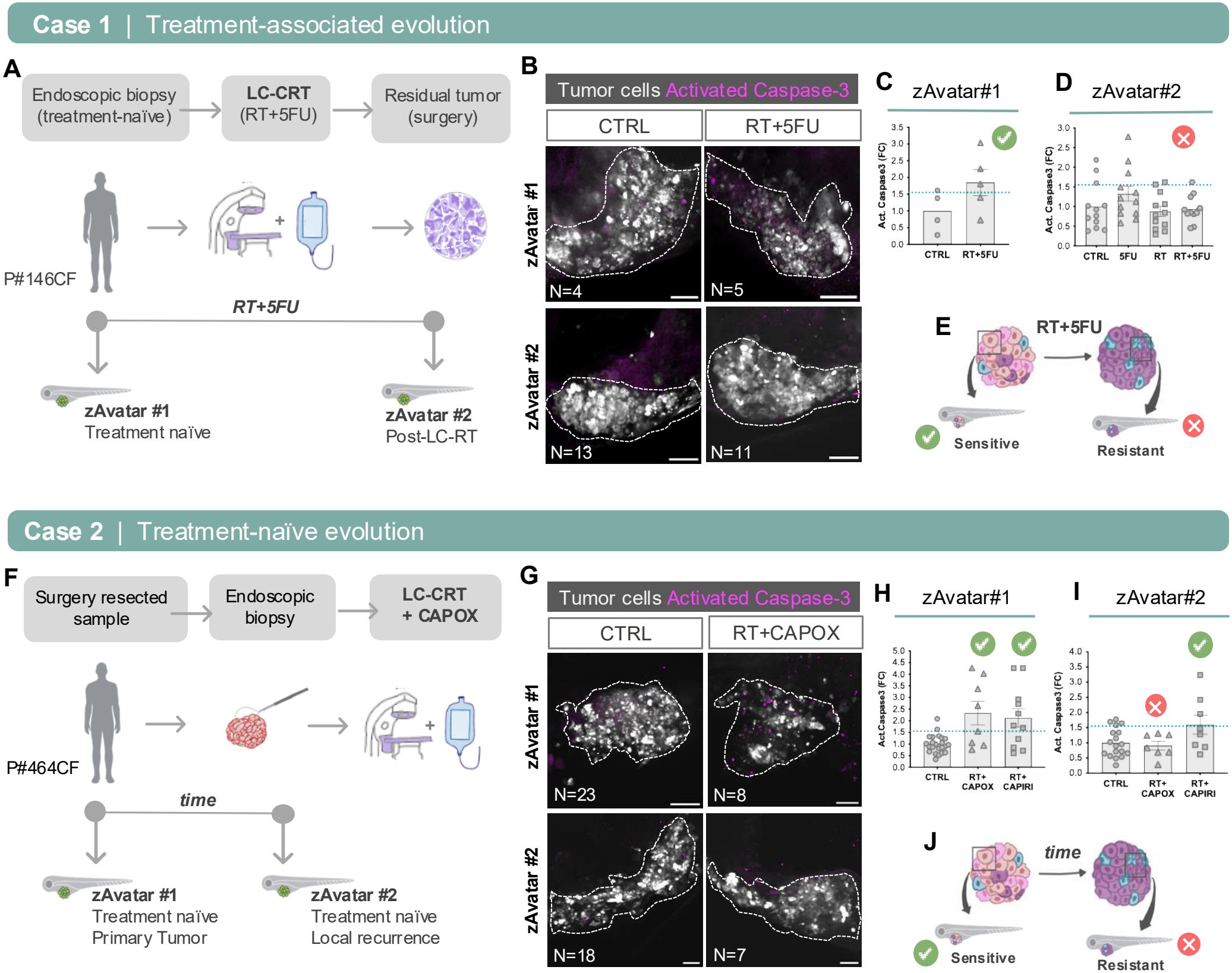
Longitudinal functional profiling reveals dynamic evolution in rectal cancer therapeutic sensitivity. Case 1 – Treatment-associated evolution. (A) Clinical timeline of rectal cancer patient 146CF. A treatment-naïve zAvatar (#1) was generated from a diagnostic endoscopic biopsy before long-course radiotherapy combined with 5-fluorouracil (LC-RT; RT+5FU). Following surgery, a second zAvatar (#2) was generated from the residual tumor (ypT3N0), allowing assessment of treatment sensitivity before and after chemoradiotherapy. (B) Representative confocal images of paired zAvatars (#1 and #2) under control and treatment conditions. Tumor cells are shown in gray and activated caspase-3 in magenta. Representative single z-stack are shown. Quantification of activated caspase-3 in the pre-treatment zAvatar#1 (C; *P*=0.1111) and post-treatment zAvatar#2 (D; *P*=0.8920; *P*>0.9999; *P*>0.9999). The dashed line indicates the apoptosis threshold derived from the ROC analysis. (E) Schematic representation of the treatment-associated change in functional sensitivity. Case 2 – Treatment-naïve evolution. (F) Schematic representation of the clinical course of patient 464CF. zAvatars were generated from a primary tumor resection specimen and from an endoscopic biopsy collected from the untreated local recurrence (1 year later), before initiation of nCRT. (G) Representative confocal images of primary tumor-derived zAvatars (#1) and local recurrence-derived zAvatars (#2) under control and RT+CAPOX conditions. The same colour code as in (B) was used. Quantification of activated caspase-3 in the zAvatar#1 (H; *P*=0.0452; *P*=0.0473) and in zAvatar#2 (I; *P*>0.9999; *P*=0.2971). (J) Schematic representation of changes in functional treatment sensitivity over time. Data in C, D, H and I are presented as AVG ± SEM. Each symbol represents one zAvatar and the total number (*N*) is indicated in the images. Scale bars: 50μm.

In the first case, paired zAvatars were established from the treatment-naïve diagnostic biopsy and the post-treatment surgical specimen of a RC patient treated with LC-RT combined with 5-fluorouracil (5FU) (**Figure 5A**). Diagnostic biopsy-derived zAvatars responded to combined RT and 5FU, displaying increased apoptosis and reduced tumor burden, consistent with a treatment-sensitive phenotype (**Figure 5B, C and Supplementary Figure S6A**). At the first response assessment patient showed a partial response. However, subsequent MRI and endoscopic findings raised suspicion of local intramural regrowth, prompting salvage total mesorectal excision. Histopathological examination confirmed persistent residual disease (ypT3N0, R0). To assess whether the residual tumor displayed altered therapeutic sensitivity, zAvatars generated from the surgical specimen were exposed to RT alone, 5FU alone, or the combined regimen. In contrast to the diagnostic biopsy-derived zAvatars, residual tumor-derived zAvatars exhibited resistance across all treatment conditions (**Figure 5D and Supplementary Figure S6B**). These findings suggest preferential elimination of treatment-sensitive tumor cells during neoadjuvant chemoradiotherapy, leaving residual disease enriched in treatment-resistant populations (**Figure 5E**).

In the second case, we identified a rare opportunity to compare treatment-naïve specimens collected from the same patient at two distinct stages of the disease course: the primary rectal tumor resected at diagnosis and a local recurrence obtained one year later, before initiation of any oncological treatment (**Figure 5F**). zAvatars derived from the primary tumor displayed a robust apoptotic response to both RT+CAPOX and RT+CAPIRI (**Figure 5G, H**). In contrast, zAvatars established from the recurrent tumor, one year later, exhibited an altered treatment sensitivity profile. RT+CAPOX failed to induce a significant increase in apoptosis, whereas RT+CAPIRI still induced apoptosis, indicating retained sensitivity to this combination (**Figure 5G, I**). Tumor size quantifications for both timepoints are shown in **Supplementary Figure S7B**. Thus, despite the absence of previous oncological treatment, the treatment sensitivity profile evolved over time, as illustrated in **Figure 5J**.

Together, these cases illustrate the ability of zAvatars to capture dynamic changes in therapeutic sensitivity, both following treatment and during disease progression.

## DISCUSSION

Predicting response to neoadjuvant therapy remains a major unmet need in rectal cancer (RC), particularly with the adoption of total neoadjuvant therapy (TNT) and organ-preserving strategies, in which treatment response guides decisions regarding surgery and treatment intensification. Although clinical, imaging, morphological, genetic, and molecular biomarkers have been proposed ^34,35^, none has yet demonstrated sufficient validation for routine prospective treatment selection.

In this prospective, two-institution co-clinical study, we evaluated a functional in vivo test using biopsy-derived RC zAvatars as a predictor of response to neoadjuvant (chemo)radiotherapy. Among the 30 RC patients evaluable for clinical correlation, all tumors classified as zAvatar-resistant corresponded to clinically poor responders, suggesting that the assay may be particularly informative for identifying a subset of patients unlikely to benefit from the planned neoadjuvant treatment. Such information could support earlier consideration of alternative systemic strategies, treatment intensification, or upfront surgery.

The proportion of patients who could benefit from pretreatment identification of treatment resistance might be underestimated when poor response is defined solely by MRI tumor regression grade. MRI-based assessment may also be influenced by timing, fibrosis, mucinous change, imaging sensitivity, and interobserver variation ^44^ , with limited concordance between MRI-based and pathological tumor regression grades previously reported ^45,46^. In our cohort, 27,6% of patients presented with mrTRG4 at the first response assessment, whereas 14 of 30 patients (47%) were ultimately classified as poor responders based on integrated clinical, radiological and pathological assessments. Notably, in two illustrative cases with discordant MRI and pathological findings, pretreatment zAvatar predictions were consistent with the pathological outcomes. A pretreatment functional assessment of therapeutic sensitivity could therefore complement conventional clinicopathological and imaging-based approaches to patient stratification.

Neoadjuvant therapy in RC is associated with acute and long-term treatment-related toxicity, as well as deterioration in nutritional and functional status, including skeletal muscle loss and weight loss ^37,38^. Furthermore, TNT may increase surgical complexity by altering tissue quality and making surgical planes more difficult to identify during total mesorectal excision^39^. Thus, patients with treatment-resistant tumors may be exposed to the detrimental effects of neoadjuvant therapy without achieving meaningful tumor regression. In our study, separate testing of radiotherapy and chemotherapy revealed marked interpatient heterogeneity in sensitivity to each treatment modality. Given the limited evidence guiding treatment selection after poor response to chemoradiotherapy, these findings support the investigation of individualised neoadjuvant regimens based on pretreatment functional profiling.

A key feature of the zAvatar-test is the ability to assess treatment sensitivity directly from treatment-naïve endoscopic biopsies without ex vivo tumor expansion. Although patient-derived organoids have demonstrated the ability to capture interpatient differences in RC treatment sensitivity ^11–14^, their generation commonly requires several weeks of tissue expansion and predominantly captures the epithelial compartment. By contrast, zAvatars retain cellular and stromal components of the original biopsy during the experimental window ^18,22,24^. The optimised cold-snare macrobiopsy protocol improved the recovery of viable tumor material, and the treatment-response readout was obtained within approximately 10 days, a clinically relevant timeframe for treatment planning. These features may facilitate integration of the zAvatar-test into the diagnostic pathway for newly diagnosed RC patients. The feasibility of testing cryopreserved biopsies collected at an independent institution further supports the potential scalability of the zAvatar-test across countries.

An important consideration is the difference between the biological processes captured by the zAvatar assay and those underlying clinical response. The assay measures treatment-induced apoptosis within approximately 48 h of irradiation, whereas clinical/pathological responses reflect the cumulative effects of treatment over several weeks to months, including tumor cell death, DNA damage and repair, mitotic catastrophe, immune-mediated clearance, and tissue remodeling ^42,43^. The zAvatar should therefore be interpreted as a functional readout of early tumor-intrinsic treatment sensitivity. This distinction may partly explain the lack of full concordance between functional and clinical assessments.

Our longitudinal analyses revealed changes in therapeutic sensitivity following treatment and at disease recurrence. These findings are consistent with evidence of treatment-associated transcriptional and genomic alterations, including enrichment of CMS4 and EMT signatures and resistance-associated genomic alterations ^47,48^. Although the underlying mechanisms were not investigated in our study, longitudinal functional profiling may help capture evolving therapeutic vulnerabilities and inform subsequent treatment strategies.

Several limitations should be considered. The correlation cohort was modest in size, and the threshold used to classify zAvatars was derived from the same cohort. The assay did not distinguish among partial, near-complete, and complete responses. Furthermore, the experimental treatment schedule did not reproduce clinically used fractionated radiotherapy, overall treatment time, or sequential chemotherapy administration. Finally, zAvatar generation depends on sufficient viable tumor tissue, and a limited biopsy specimen may not fully capture tumor heterogeneity. Combining functional profiling with complementary approaches, such as molecular characterization, circulating tumor DNA, MRI-based radiomics, or AI-based imaging models, may provide a more comprehensive framework for individualized response prediction in the neoadjuvant setting ^49–51^.

Beyond rectal cancer, the zAvatar platform may be extended to other solid tumors with heterogeneous responses to radiotherapy. Functional profiling could also support patient stratification in clinical trials, particularly those investigating alternative neoadjuvant regimens, treatment intensification, or novel therapeutic combinations, potentially improving trial efficiency and facilitating clinical translation novel radiotherapy approaches.

In conclusion, our study demonstrates the feasibility of assessing individual tumor sensitivity to neoadjuvant (chemo)radiotherapy directly from diagnostic endoscopic biopsies. The ability of the zAvatar-test to identify a subset of patients with treatment-resistant tumors before therapy initiation opens new perspectives for functional patient stratification and the development of more individualised treatment strategies in rectal cancer.

## Data Availability

All data produced in the present study are available upon reasonable request to the authors.

## Acknowledgments

We would like to thank all patients who participated in the study. We are grateful to the Gastroenterology, Surgery, and Pathology Departments at the Champalimaud Clinical Center and the Netherlands Cancer Institute, as well as to the Radiotherapy Service of the Champalimaud Clinical Center (Ruben Coutinho, Maria Cardoso, Sandra Vieira, Joep Stroom, Carlo Greco). We also acknowledge the support of the Champalimaud Fish Platform and the Biobank of the Champalimaud Foundation (Hasti Calá). Finally, we are grateful to Prof. Bill Heald for his support throughout this project.

## Author contributions

BC conceived the study, designed and performed the experiments, analysed the data, and wrote the original manuscript. RF conceived the study, supervised the research, acquired funding, and contributed to manuscript writing and revision. OP, CC, and SB contributed to the recruitment and analysis of patient data. RRT, LF, GB, BG, MCM, and BCa provided patient tumor samples. TC performed cytological quality control of the samples. AG performed the statistical analyses. RC contributed to the preparation of graphical illustrations. MJB performed imaging assessments. BG and GB contributed to study supervision. All authors critically reviewed the manuscript and approved its final version.

## SUPPLEMENTARY FIGURES

**Supplementary Figure S1.**
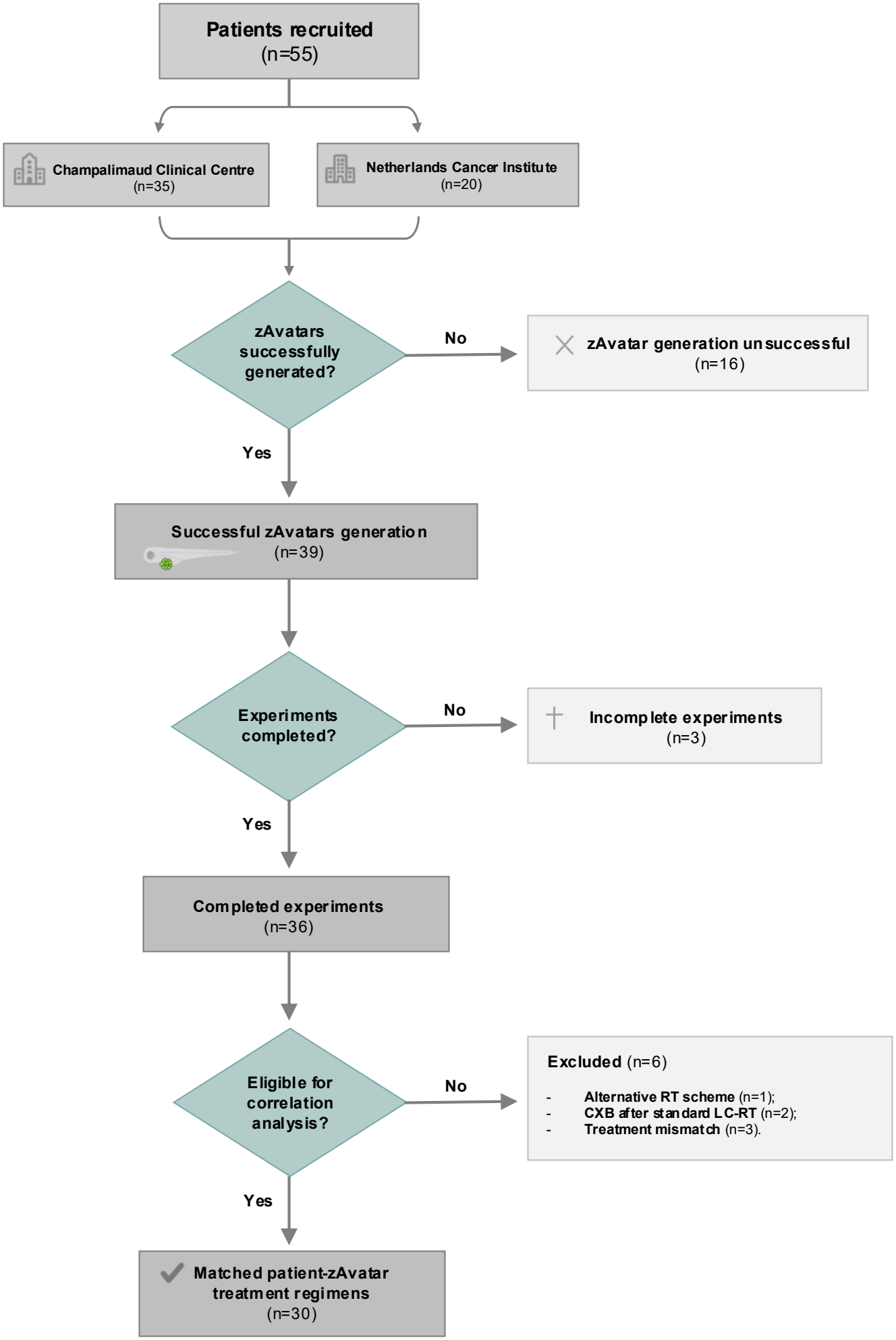
Patient recruitment and study inclusion flowchart. Flowchart illustrating patient recruitment, zAvatar generation, experimental completion, and selection of matched patient–zAvatar treatment regimens included in the correlation analyses. Of the 55 recruited patients, successful zAvatars were generated for 39 cases, 36 experiments were completed, and 30 cases met the eligibility criteria for correlation with clinical response.

**Suplementary Figure S2.**
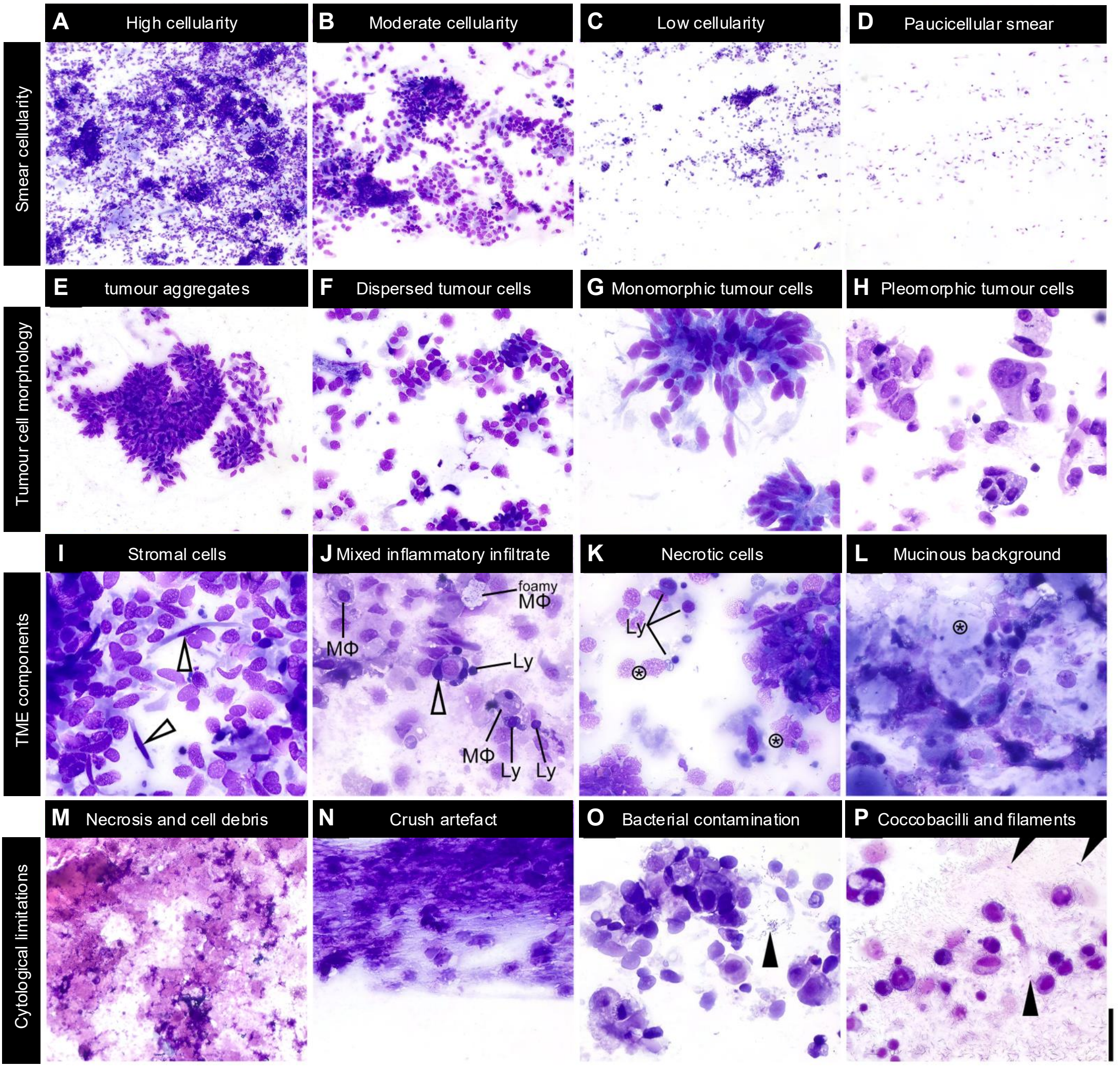
Representative cytological features of Giemsa-stained colorectal biopsy smears used for quality assessment in zebrafish avatar generation. Representative smears illustrate the main cytological parameters included in the QC scoring system. (A–D) Overall smear adequacy and tumor cellularity, ranging from highly cellular, tumor-rich smears suitable for injection (A), to moderately cellular/adequate (B), low-cellularity (C), and paucicellular or poorly representative smears (D). (E–H) Tumor-cell arrangement and cytomorphology, including cohesive tumor aggregates (E), dispersed single tumor cells (F), aggregates composed of relatively monomorphic columnar to spindloid tumor cells (G), and highly pleomorphic single tumor cells (H). (I–L) Background and non-tumor components affecting sample quality (open arrowhead) (I), mixed inflammatory infiltrates composed of macrophages MΦ, lymphocytes and plasma cells (Ly) (J, K), and abundant mucus/mucinous background (L). Note the stromal and inflammatory cells closely surrounding a tumor cell (open arrow) in panel J, and the numerous necrotic cells with naked nuclei in the background (asterisks) in panel K. (M–P) Limiting features affecting cytological interpretation and predicted sample suitability, including necrosis and cellular debris (M), crush/squash artefact (N), and microbial contamination, with presence of mixed bacillary and spiral bacteria (O), and abundant paired coccobacilli (black arrowhead) and filamentous bacteria in the smear background (P). *Giemsa stain. Objective magnifications: 5× (A, C, D; scale bar = 300 µm), 10× (B, E; scale bar = 150 µm), 20× (F; scale bar = 75 µm), and 40× (G–P, scale bar = 40 µm)*.

**Supplementary Figure S3:**
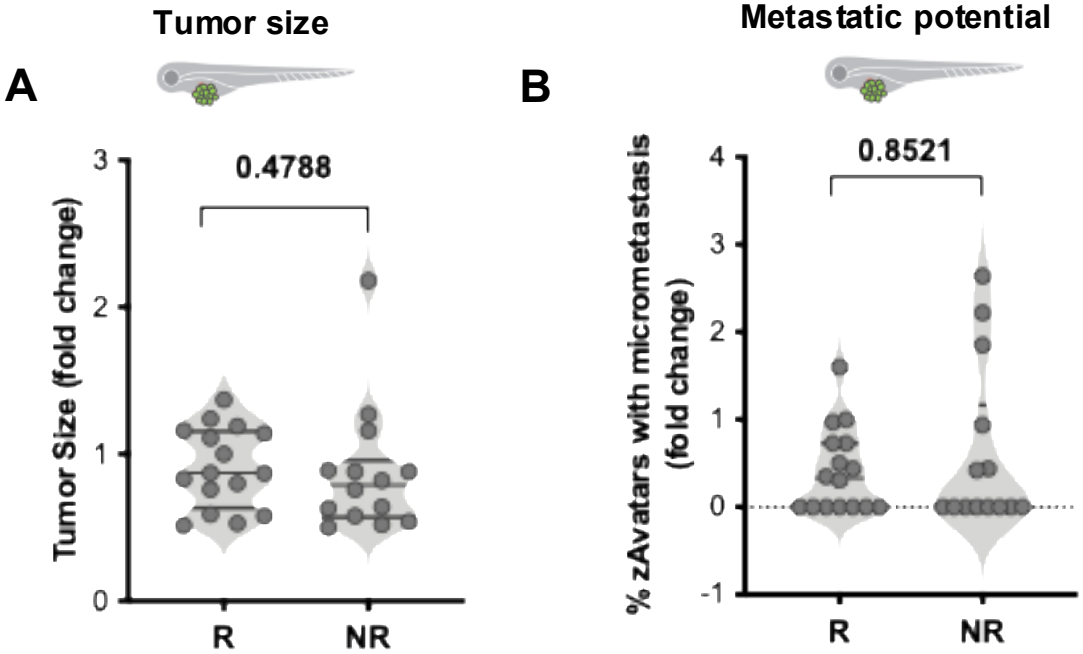
Tumor size and metastatic dissemination show no significant association with clinical response. Treatment-induced changes in tumor size (A) and metastatic dissemination (B) were quantified in rectal cancer zAvatars and were not significantly associated with clinical response to neoadjuvant treatment. Each dot represents the mean fold change across the zAvatars generated from the corresponding patient (*N*=30 patients).

**Supplementary Figure S4.**
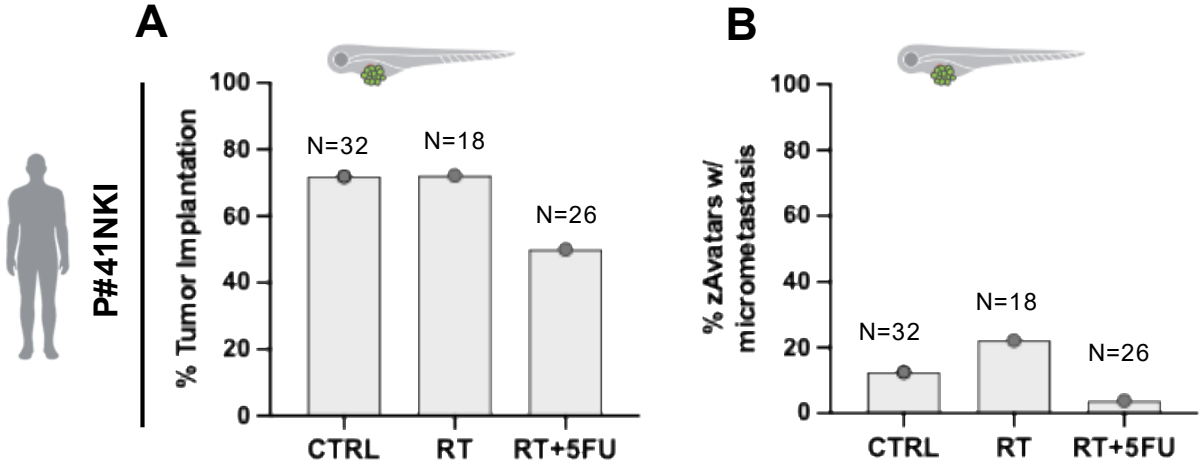
Implantation efficiency and metastatic dissemination of P#41NKI zAvatars (related to Figure 3). Implantation efficiency (A) and metastatic dissemination (B) of P#41NKI zAvatars were assessed at 3dpi. The total number of zAvatars analyzed (*N*) is indicated in the graphs.

**Supplementary Figure S5.**
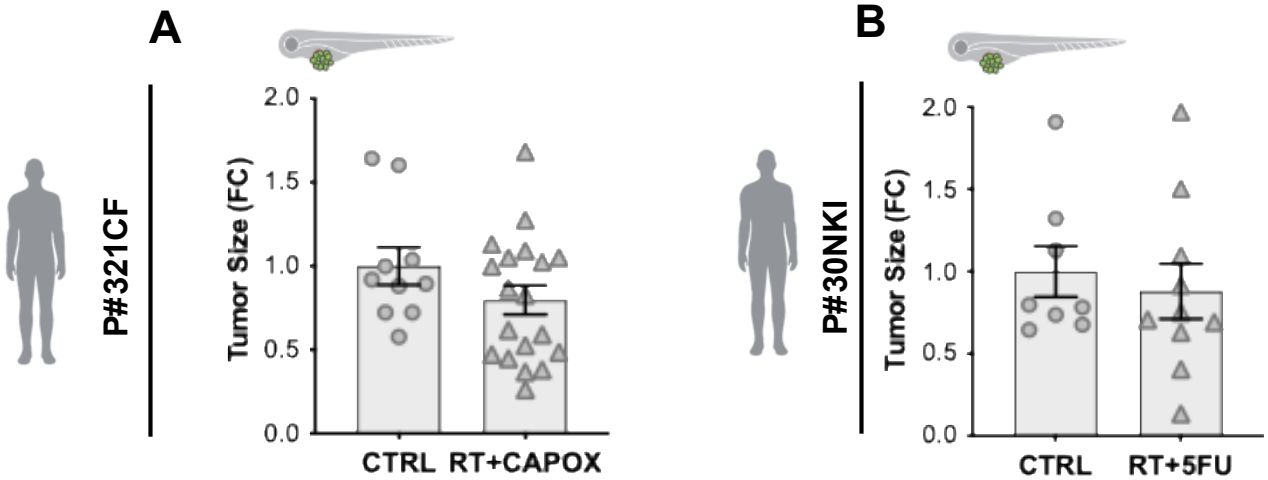
Tumor size fold change of zAvatars from patients P#321CF and P#30NKI (relative to Figure 4). A, *P*=0.2915; B, *P*=0.5148. Data are expressed as AVG±SEM. Each symbol represents one zAvatar.

**Supplementary Figure S6.**
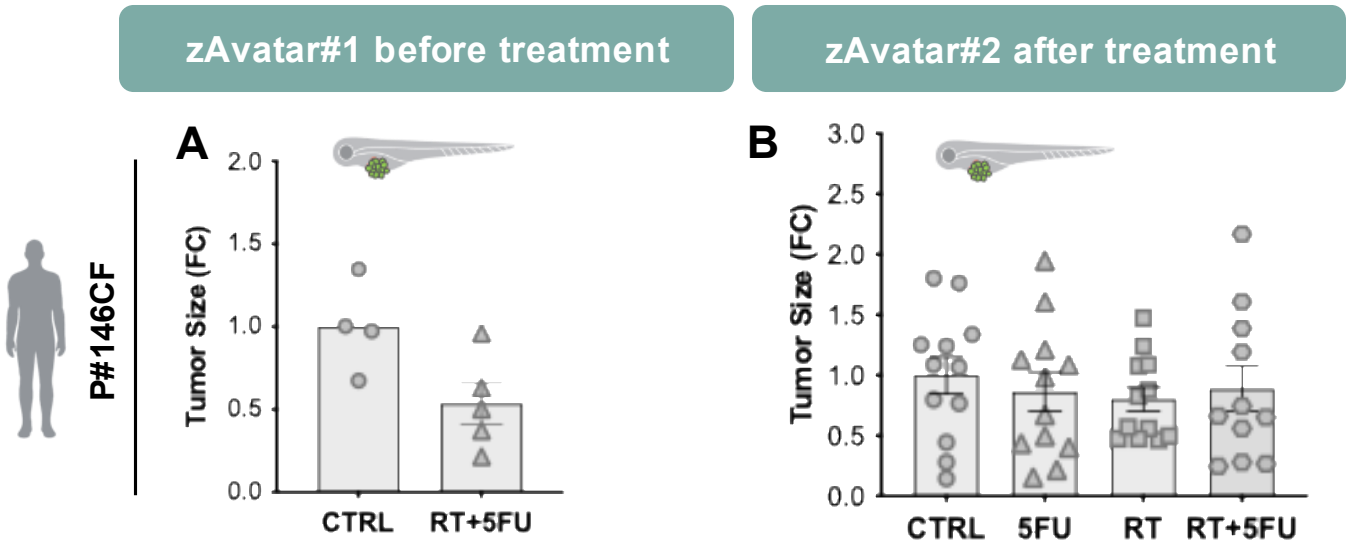
Tumor size from pre-treatment biopsy and matched surgical specimen (related to Figure 5). Quantification of tumor size fold change of zAvatars generated from the pre-treatment endoscopic biopsy (A, *P*=0.0317) and the corresponding post-treatment surgical specimen (B, *P*>0.9999 for the three conditions) from P#146CF. Data is expressed as AVG±SEM. Each symbol represents one zAvatar.

**Supplementary Figure S7.**
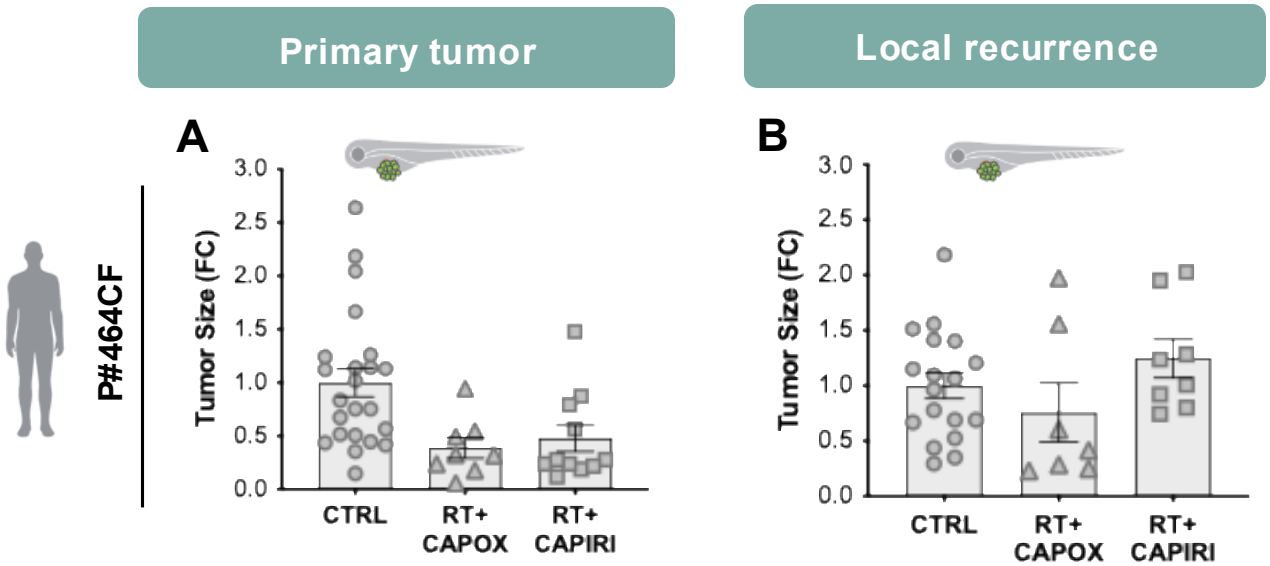
Tumor size of longitudinal treatment-naïve zAvatars from P#464CF (related to Figure 5). Quantification of tumor size fold change in zAvatars generated from the treatment-naïve primary surgical specimen collected at diagnosis (A; *P*=0.0163; *P*=0.0195) and from the corresponding treatment-naïve endoscopic biopsy obtained from a local recurrence one year later (B; *P*=0.5582; *P*=0.9265). Data is expressed as AVG±SEM. Each symbol represents one zAvatar.

## SUPPLEMENTARY TABLES

**Supplementary Table S1. Baseline demographic, clinicopathological, and treatment characteristics of the evaluable patient cohort (n=30).** Data are presented as median (range) or n (%). EMVI=extramural venous invasion. MRF=mesorectal fascia. pMMR=proficient mismatch repair. RT=radiotherapy.

**Supplementary Table S2: Individual clinical variables and assessments following neoadjuvant radiotherapy-based treatment.** Individual-level clinical and radiological assessments at the first and second post-treatment evaluations, treatment management, pathological findings when available, and last known follow-up status for the 30 patients included in the correlation analysis. Study IDs were newly assigned and are not linked to identifiers used in the source database. Exact assessment dates, sex and gender are omitted to reduce the risk of patient re-identification. NR indicates not reported or unavailable in the source database. DWI scores were classified according to the scale described by Santiago *et al*^27^. Mandard TRG is reported for patients who underwent surgery.

Abbreviations: EMVI: extramural venous invasion; MRF: mesorectal fascia; MUT: mutated; WT: wild-type; MMR: mismatch repair; mrTRG, MRI tumor regression grade; DWI: Diffusion-Weighted Imaging; LC-RT, long-course radiotherapy; SCRT, short-course radiotherapy; WW, Watch-and-Wait. * No possibility to undergo surgical treatments. # Patient died due to disease progression.

**Supplementary Table S3. Evaluation of rectal cancer zAvatars.** Individual zAvatars are shown with the corresponding treatment-induced changes in activated caspase-3, tumor size, metastatic dissemination, and implantation efficiency, assessed at the end of the assay (3dpi). Act. caspase-3 (FC) and tumor size (FC) indicate fold change relative to untreated controls. Metastatic dissemination is reported as the percentage of zAvatars with detectable metastases in untreated controls (% METs control) and following treatment (% METs treatment), together with the corresponding fold change (MET FC). Implantation efficiency is expressed as the fold change of treatment relative to untreated controls. The overall response classification (S, sensitive; R, resistant) was based on the activated caspase-3 threshold of 1.55 derived from the ROC analysis.

**Supplementary Table S4. Pathological quality assessment of Giemsa smears used for retrospective review.** Available Giemsa smears prepared from patient biopsies prior to zebrafish avatar generation were evaluated using a standardized cytology-based quality scoring system. Slides were assessed for smear adequacy, tumor cellularity, viable tumor cell content, necrosis, contamination, inflammatory infiltrate, tumor architecture, microbial contamination, and overall cytology confidence. Individual parameter scores were integrated into an overall quality control (QC) score (0–100). Further details of the scoring system are provided in the Supplementary Methods S3.

