## Supplementary Methods for "Biopsy-derived patient avatars identify tumors unlikely to respond to neoadjuvant chemoradiotherapy in rectal cancer"

### **Supplementary Methods S1: Detailed assessment of patient response**

Patient response was assessed by integrating MRI, endoscopic and clinical findings. MRI response was assessed using the five-point MRI tumour regression grade (mrTRG) scale developed by Patel et al. ^41^: mrTRG1, complete radiological response; mrTRG2, good response; mrTRG3, moderate response; mrTRG4, slight response; and mrTRG5, no response. Diffusion-weighted imaging (DWI) was evaluated using a three-point scale: 1, absent; 2, equivocal; and 3, present. Radiological poor responders was defined as mrTRG 4-5 with areas of restricted diffusion (DWI score 3) ^42^. For patients undergoing surgery, pathological response was evaluated using tumor downstaging relative to baseline staging, together with the five-tier Mandard tumour regression grade (TRG) system ^43^: TRG1, complete regression, with fibrosis only and no viable tumour cells; TRG2, rare residual tumour cells scattered within fibrosis; TRG3, predominant fibrosis with evident residual tumour cells; TRG4, predominant tumour with limited fibrosis; and TRG5, no regression, with extensive viable tumour and no evidence of treatment effect.

For correlation with the zAvatar-test, patients were dichotomised as responders (including partial, near-complete and complete responses) or poor responders, based on the integrated assessment of treatment response. When both radiological and pathological assessments were available, pathological assessment was prioritised for final classification.

### **Supplementary Methods S2: Biopsy processing, zAvatar generation and treatment**

Cryopreserved patient samples were thawed at 37°C, washed and processed as previously described ^21,27^. Cell suspensions were labelled on ice for 5 min with CellTracker Deep Red (Invitrogen, Cat. No. C34565). Cell viability was assessed by trypan blue exclusion using a hemocytometer. Giemsa staining was performed on cell pellets before injection to evaluate sample quality and cellular composition.

Cells were microinjected into the perivitelline space (PVS) of 2 dpf zebrafish larvae using a pneumatic microinjector (Pneumatic PicoPump PV820, World Precision Instruments) under a fluorescence stereomicroscope (Axio Zoom.V16, Zeiss). Following injection, xenografts were maintained at 34°C in an incubator until further analysis ^28^. At 1 dpi, xenografts were screened under a fluorescence stereoscope for the presence of a tumour mass. Successfully injected larvae were randomly assigned to control (E3 medium) or treatment groups. All treatment groups received irradiation (25 Gy), either alone or combined with 5-fluorouracil (5FU), CAPOX or CAPIRI, depending on the corresponding clinical regimen.

For irradiation, a single 25 Gy dose was delivered using a 6 MV photon beam, according to a previously established protocol developed by our group ^20^. Dose planning was performed using the same dosimetric algorithm employed in clinical practice (ECLIPSE, Varian Medical Systems, CA, USA). Irradiation was delivered using a linear accelerator (TrueBeam, Varian Medical Systems, CA, USA), targeting the centre of a defined 30 × 30 cm field containing the 6-well plates. Plates were positioned at a source-to-surface distance of 100 cm.

Chemotherapeutic agents were diluted in E3 medium and administered at the following concentrations: 5FU, 4.2 mM; oxaliplatin, 81 μM; and irinotecan, 21 μM. Treatment solutions were renewed at 2 dpi. At 3 dpi, xenografts were euthanized and fixed overnight in 4% (v/v) formaldehyde (ThermoFisher Scientific).

### **Supplementary Methods S3: Giemsa quality assessment, immunofluorescence and image analysis**

**Quality assessment of Giemsa-stained biopsy smears**

Archived Giemsa-stained biopsy smears available for retrospective review were evaluated using a standardized cytology-based quality assessment. Individual parameter scores and the resulting composite quality control (QC) score are summarized in **Supplementary Table S1**, while representative examples of the evaluated cytological features are shown in **Supplementary Figure S2**. The scoring system comprised 14 parameters reflecting specimen adequacy, tumor content, viability, contamination, inflammatory background, tumor architecture, and overall cytological confidence. Individual parameter scores were combined into a composite QC score ranging from 0 to 100, with higher scores indicating higher-quality, tumor-enriched specimens.

**Zebrafish xenograft immunofluorescence**

Whole-mount immunofluorescence was performed on zebrafish avatar xenografts as previously described ^27,28^. Primary antibodies included rabbit anti-cleaved Caspase-3 (Cell Signaling Technology, Cat. No. 9661) and mouse anti-human mitochondria (Merck Millipore, Cat. No. MAB1273; 1:100 dilution). Secondary antibodies included DyLight 594-conjugated anti-rabbit IgG (ThermoFisher Scientific, Cat. No. 35510) and DyLight 488-conjugated anti-mouse IgG (ThermoFisher Scientific, Cat. No. 35502), applied together with DAPI for nuclear staining.

**Confocal microscopy and image analysis**

Zebrafish xenografts were imaged using a Zeiss LSM 710 or BC43 Andor Benchtop Confocal Microscope. Sequential z-stack images were acquired at 5-μm intervals and manually analysed using ImageJ software. Tumour size was quantified by summing the number of DAPI-positive/Deep Red-positive tumour cells across all z-stack slices. Apoptosis was quantified as the percentage of activated Caspase-3-positive tumour cells by manually counting apoptotic cells throughout the entire tumour volume. Both parameters were expressed as fold change relative to the corresponding untreated control.

**Implantation and metastatic potential**

Engraftment and metastatic potential were assessed at 3 dpi as binary outcomes (present/absent). Engraftment was defined by the presence of a tumour in the PVS, whereas metastatic dissemination was defined by the presence of tumour cells at sites distant from the primary injection site. Both parameters were expressed as the percentage of zAvatars exhibiting the corresponding phenotype under each experimental condition.

### **Supplementary Methods S4: Statistical analysis**

Descriptive statistics were performed for patient demographic and clinicopathological characteristics. Categorical variables are presented as frequencies and percentages, whereas continuous variables are summarized as median, first quartile (Q1), third quartile (Q3), interquartile range (IQR), minimum and maximum values. The choice between parametric and non-parametric tests was based on data distribution and inspection of the corresponding graphical distributions.

Age was calculated as the interval between the date of biopsy collection and the patient's date of birth, expressed in years. Missing data were handled using complete-case analysis for each variable; no imputation was performed.

Receiver operating characteristic (ROC) curve analysis was performed to evaluate the ability of zAvatar-induced apoptosis to discriminate between responders and non-responders to neoadjuvant chemoradiotherapy. Predictive performance was assessed by calculating the area under the ROC curve (AUC) with its corresponding 95% confidence interval (CI). The optimal apoptosis cut-off was determined using the Youden index (J = sensitivity + specificity − 1), selecting the threshold that maximized combined sensitivity and specificity. Sensitivity, specificity, positive predictive value (PPV), negative predictive value (NPV) and overall accuracy were subsequently calculated using this threshold.

For experimental data, comparisons between two groups were performed using an unpaired Student's t-test for normally distributed data or the Mann–Whitney U test for non-parametric data. Whenever a value appeared to deviate markedly from the dataset mean, the dataset was further examined using the GraphPad Outlier calculator (Grubbs’ test; https://www.graphpad.com/quickcalcs/Grubbs1.cfm)

Descriptive statistics and ROC curve analyses were performed using Python version 3.14.7 with the pandas and scikit-learn packages. All other statistical analyses and graphical representations were generated using GraphPad Prism version 9 (GraphPad Software). All tests were two-sided, and P values <0.05 were considered statistically significant. Statistical significance was indicated as follows: ns, P>0.05; P≤0.05 (*); P≤0.01 (**); ***P***≤0.001 (***); and P≤0.0001 (******). Data are presented as mean ± standard error of the mean (SEM), unless otherwise indicated.
